# Rapid metabolization of [^18^F]-FAC precludes its use as a PET surrogate biomarker of gemcitabine uptake in pancreatic cancer patients

**DOI:** 10.64898/2026.12.17.26370641

**Authors:** Milan Grkovski, James Russell, Naga Vara Kishore Pillarsetty, Darren R. Veach, Serge K. Lyashchenko, Eva Burnazi, Alexandre Franca Velo, Pat B. Zanzonico, Abraham Wu, Kenneth Yu, Heiko Schöder, John L. Humm

## Abstract

**Background:** [^18^F]-FAC (2’-deoxy-2’-[18F] fluoro-β-D-arabinofuranosylcytosine) is a nucleoside analog with close structural similarity to gemcitabine, a common chemotherapeutic agent for pancreatic cancer. We investigated the feasibility of imaging drug delivery to tumors with [^18^F]-FAC positron emission tomography (PET).

**Results:** Six patients with pancreatic ductal adenocarcinoma underwent dynamic PET (0-30 min) after intravenous [^18^F]-FAC injection of 276±72 MBq, followed by a whole-body PET. Blood samples were collected and counted for all patients. Radiometabolites were analyzed with high performance liquid chromatography. Most of the [^18^F]-FAC was found to be metabolized within the first 5 minutes. Consequently, minimal accumulation and no significant focal abnormal uptake was noted in the investigated lesions, which were generally better visualized on the contrast-enhanced CTs.

**Conclusions:** Rapid metabolization of ^18^F-FAC in vivo precludes its use as a PET imaging agent of drug delivery in pancreatic cancer.

## INTRODUCTION

Pancreatic ductal adenocarcinoma (PDAC) remains the most lethal common solid malignancy with an increasing incidence, limited therapeutic progress, and a 5-year relative survival rate of 13% (*1*). The modest progress in therapy outcomes for PDAC suggests that improving treatment outcomes will require the development of more effective drugs targeting relevant disease-driving genes (*KRAS, CDKN2A, TP53*, and *SMAD4*) and exploiting dysregulated pathways (RAS/MAPK, PI3K/AKT, TGF-β, Notch, and Wnt/β-catenin), with other additional actionable targets being sought (*2*). However, the research should also consider the most effective use of currently available agents. There are several standard chemotherapeutic agents, often used in combination with one another, but little is known about their uptake and distribution within PDAC tumors.

Gemcitabine remains the most commonly employed chemotherapeutic agent for patients with PDAC (*3*), whilst being included as a co-agent in roughly a third of currently ongoing Phase 2 and 3 clinical trials (source: www.clinicaltrials.gov). The efficacy of these treatments is evaluated via progression free survival and overall survival; however no data are available on the magnitude and spatial distribution of intratumor drug concentration within individual tumors. This is particularly relevant in PDAC, where drug delivery is limited not only by systemic pharmacokinetics but also by tumor-specific barriers, including hypovascularity, dense desmoplastic stroma, high interstitial fluid pressure, and heterogeneous perfusion. There is an urgent need to develop non-invasive and quantitative biomarkers for chemotherapy drug uptake as an approach for predicting chemo-responsiveness on a patient by patient basis, as well as to support the development of strategies designed to improve tumor drug penetration.

[^18^F]-FAC-2’-deoxy-2’-[^18^F] fluoro-β-D-arabinofuranosylcytosine ([^18^F]-FAC) is a fluorinated deoxycytidine analog with close structural and metabolic similarity to gemcitabine. Previously, we have developed a clinically translatable methodology for the synthesis of [^18^F]-FAC (*4*) and demonstrated that [^18^F]-FAC uptake reflects gemcitabine distribution in human orthotopic and genetically modified murine pancreatic cancer models (*5*). A significant correlation was observed between intratumor uptake of [^18^F]-FAC and [^14^C]-gemcitabine when both tracers were counted in dissected tissue; this correlation held when ^18^F activity concentrations were obtained from positron emission tomography (PET) images. Good spatial agreement was observed by digital autoradiography when comparing the microdistributions between ^18^F-FAC and ^14^C-gemcitabine when these agents were co—administered in three patient derived xenograft models of pancreatic cancer (*6*). Additionally, the effects of pretreatment with the stromal modulating agent PEGylated recombinant human hyaluronidase (PEGPH20) on gemcitabine uptake could be predicted by [^18^F]-FAC imaging (*6*). [^18^F]-FAC PET would thus in principle report on both factors specific for gemcitabine (relevant enzyme levels), and more general issues of tumor desmoplasia (*7*), one of the main contributing factors to PDAC chemoresistance (*8*).

An important limitation of [^18^F]-FAC is its susceptibility to cytidine deaminase-mediated deamination. This metabolic instability has been recognized previously and was a major reason for the development of more stable second-generation deoxycytidine kinase-targeted probes, including [^18^F]-CFA and related analogs (Kim16). These newer probes have improved metabolic stability and are better suited for imaging deoxycytidine kinase-dependent nucleoside salvage pathway activity. However, because they are designed to resist cytidine deaminase degradation, they primarily isolate the activation/phosphorylation component of nucleoside analog metabolism and do not fully capture cytidine deaminase-mediated inactivation, which is highly relevant to gemcitabine pharmacology.

The rationale for the present study was therefore not that [^18^F]-FAC would necessarily outperform cytidine deaminase-resistant tracers as a general PET imaging agent. Rather, we evaluated whether its dual susceptibility to deoxycytidine kinase-mediated phosphorylation and cytidine deaminase-mediated deamination would allow [^18^F]-FAC PET to serve as a closer surrogate of net gemcitabine-like tumor delivery and retention in PDAC patients. Specifically, we sought to determine whether sufficient intact [^18^F]-FAC would remain available during the imaging window to permit quantification of tumor uptake in patients with pancreatic ductal adenocarcinoma. The objective of this pilot clinical study was to assess the feasibility of using [^18^F]-FAC PET to image gemcitabine-like drug delivery in PDAC.We hypthesized that if tumor uptake of [^18^F]-FAC could be measured in PDAC patients, it might be helpful to identify patients who would be more versus less responsive to gemcitabine chemotherapy.

## METHODS

### Patient selection

The pilot PET imaging research protocol was approved by the Institutional Internal Review Board and by the Radioactive Drug Research Council to study the uptake and distribution of [^18^]-FAC in patients with PDAC whose standard of care treatment includes gemcitabine used alone or in combination with Abraxane or other therapeutics. Consecutive patients were approached and asked to participate in this research. All patients signed an Institutional Review Board-approved informed consent form regarding the examination and use of anonymous data for research and publication purposes. Patient inclusion criteria included histologically confirmed primary or metastatic PDAC, measurable or evaluable solid disease per RECIST v1.1 criteria, ≥18 years old, ≥3 months life expectancy, negative serum pregnancy test and Karnofsky Performance Status ≥70.

### [^18^F]-FAC PET imaging

[^18^F]-FAC was synthesized as previously reported (*4,6*). [^18^F]-FAC PET session consisted of a 30-min dynamic PET acquisition over the tumor, concurrent with an intravenous [^18^F]-FAC injection of 276±72 MBq, followed by a whole-body (vertex of skull to proximal thigh) PET scan to obtain biodistribution data. Imaging was performed on a GE Discovery 710 PET/CT scanner (GE Health Care Inc., Waukesha, WI). The computed tomography (CT) images were acquired with 120 kVp, 56 mAs, and 3.75-mm slice thickness. All PET emission data were corrected for attenuation, scatter, and random events, and iteratively reconstructed into a 128×128×47 matrix (voxel dimensions: 5.47×5.47×3.27 mm^3^) using an ordered subset expectation maximization algorithm (2 iterations, 16 subsets) incorporating time-of-flight and point spread function modeling. A Gaussian post-filter of 6.4-mm full width at half maximum was applied.

### Blood Sample Analysis

Activity in whole blood and plasma specimens was radioassayed with a calibrated well counter (1480 Wallac Wizard 3 automatic γ-counter; Perkin Elmer, Inc.) after separating blood and plasma by centrifuge (4,000 rpm for 10 min at 4°C). Venous blood samples were obtained at nominal times of: 1, 5, 15, 35 and 65 mins post injection. The measured activity concentrations were converted to kBq/cc. Metabolite analysis of activity in plasma was performed on 3 of 6 patients by reversed-phase high-performance liquid chromatography with in-line radiation detection on samples obtained up to 65 min after injection.

Radio-HPLC was performed on a Shimadzu Prominence HPLC system (Shimazdu Scientific Instruments, Somerset, NJ) comprised of an LC20AB dual pump module, DGU-20A3R degasser, SIL-20ACHT autosampler, SPD-20A UV-Vis detector and a Bioscan Flow-Count B-FC-1000 with PMT/NaI radioactivity detector in-line. Separations were run on an analytical 4.6 × 250 mm Gemini-NX C18 HPLC column (Phenomenex Inc., Torrance, CA). HPLC conditions were: mobile phase A, 10 mM pH 5 NH4OAc; B, CH3CN; 1.0 mL/min flow rate; λ = 254 nm; injection volume 20–50 µL; gradient 0% B to 10% B over 10 min with 95% B wash. Blood samples were centrifuged 10 min at 1,000×g at 4°C for 5 minutes and the plasma isolated. Plasma (1mL) was treated with 3mL of 4:1 acetonitrile:methanol to precipitate protein which was placed in a Costar Spin-X centrifugal filter (Corning), then centrifuged at 5,000×g at 4°C for 5 minutes. The large volume of filtrate was concentrated using a Biotage V-10 evaporator to near dryness (40°C setpoint). The concentrate was resuspended in 200µL of ammonium acetate buffer. 50 uL of this concentrate was analyzed by HPLC. An F-18 FAC standard sample was obtained from the patient injection syringe and run on radioHPLC (t_R_=9.9min).

### Image analysis

Lesions were identified by the experienced nuclear medicine physician with the assistance of contrast-enhanced CT. Processing of dynamic PET data was performed in PMOD v4.202 (PMOD Software, RRID:SCR_016547). Time–activity curves and standardized uptake value (SUV) corrected by body weight were derived from lesion volumes of interest, as well as from normal organs that were within the field of view (liver, spleen, kidneys, muscle, vertebrae). Input function was image-derived by manually defining a narrow cylindrical region of interest over the descending aorta on the early frame with the highest image intensity. Irreversible and reversible 1-tissue-compartment and 2-tissue compartment pharmacokinetic models with a blood fraction component were investigated to calculate the kinetic rate constants K_1_, k_2_, k_3_, and k_4_.

## RESULTS

Six PDAC patients (3F and 3M; median age = 72 years, range = 54-81 years) participated in the study (Table 1). Minimal accumulation and no significant focal abnormal uptake were observed in the investigated lesions (Figure 1), which were generally better visualized on the contrast-enhanced CTs. Physiologic radiotracer accumulation was typically seen in salivary glands, myocardium, liver, spleen, and to a lesser extent in stomach wall, adrenal glands and skeletal muscle. The primary excretion route for the radiotracer was renal. Lesion time-activity data (Figure 2) indicated no specific binding of the radiotracer in any of the 6 patients. Reversible 1-tissue and 2-tissue-compartment models resulted in a better fit of the lesion time-activity data; however pharmacokinetic modeling results are not identifiable (due to rapid metabolization and consequently poor tumor uptake and accumulation of the radiotracer). One patient also underwent a [^18^F]Fluorodeoxyglucose ([^18^F]-FDG) PET scan 9 days before [^18^F]-FAC PET, which demonstrated increased FDG-avid soft tissue within the surgical bed, encasing the proximal left gastric artery and extending into the gastrohepatic ligament, with maximum SUV of 6.1 (Figure 3).

**Table 1.** Patient characteristics.

| Patient # | Prior primary tumor resection | Prior chemotherapy | Prior radiotherapy | Stage at enrollment | Tumor size | Metastatic sites | Overall survival (months) |
|---|---|---|---|---|---|---|---|
| 1 | No | No | No | III | 5.9 x 5.4 cm | None | 2 |
| 2 | Yes | Yes | No | IV | 2.2 x 2.1 cm | Tumor bed, distant lymph nodes | 16 |
| 3 | Yes | Yes | No | IV | 2.3 x 1.6 cm | Liver | 15 |
| 4 | No | Yes | Yes | IV | 4.1 x 1.9 cm | Lung, peritoneum | 4 |
| 5 | No | No | No | III | 4.8 x 4.4 cm | None | 13 |
| 6 | NO | No | No | III | 3.6 x 2.1 cm | None | Alive (20 months post-enrollment) |

**Figure 1.**
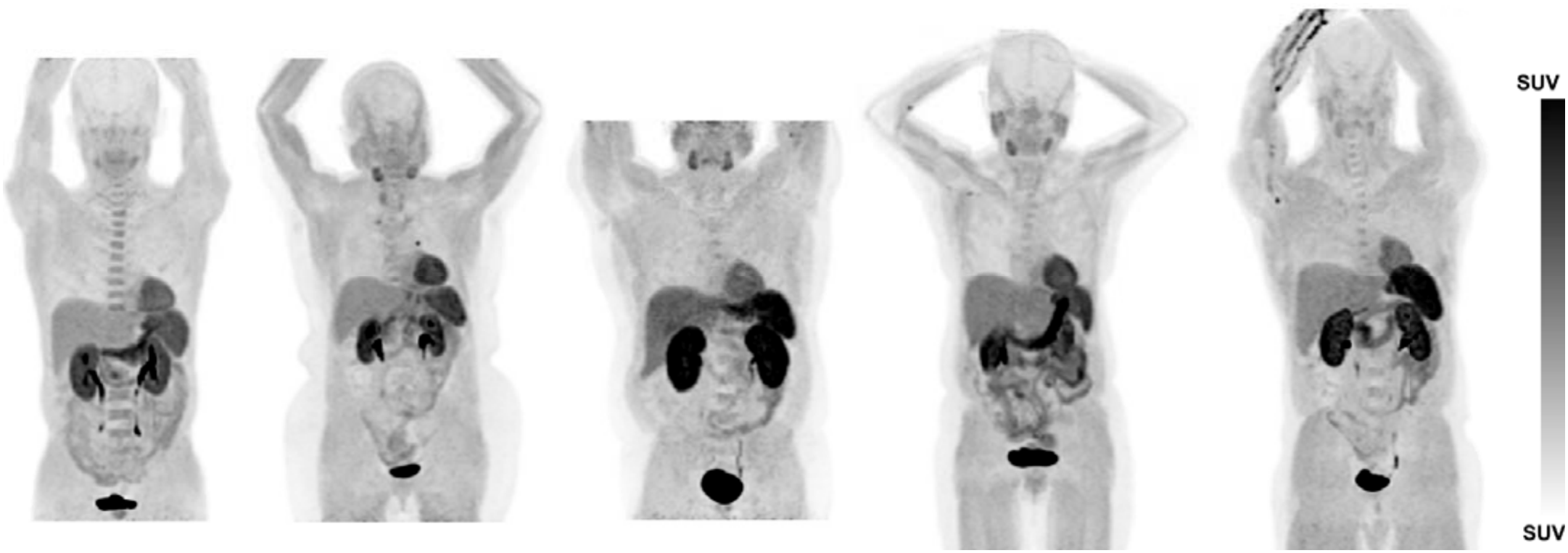
Maximum intensity projection images of all 6 PDAC patients imaged with ^18^F-FAC. Maximum intensity projection [^18^F]-FAC PET images of six pancreatic ductal adenocarcinoma patients, acquired at approximately 1-hr post-injection.

**Figure 2.**
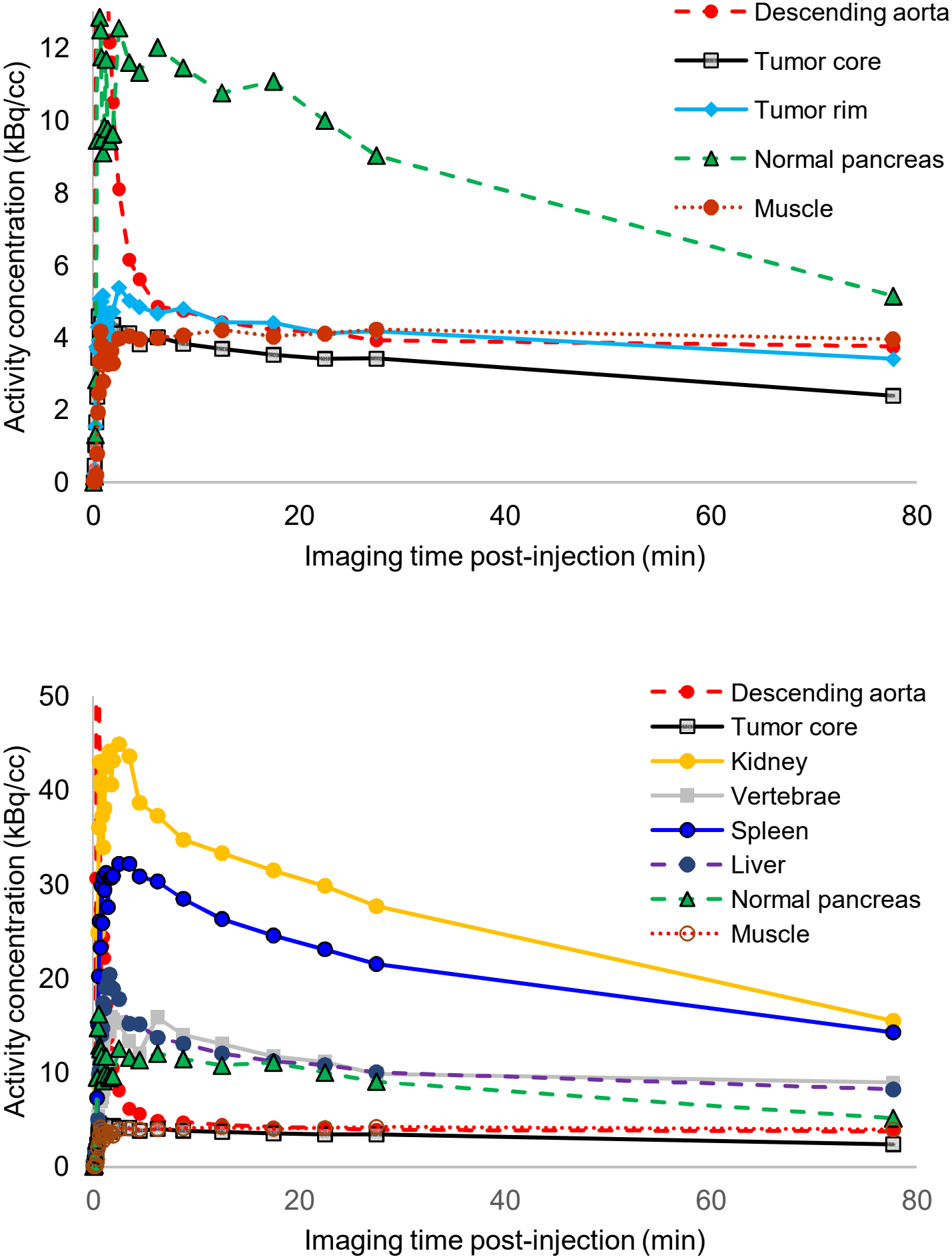
Time-activity data for selected regions of interest for a patient with a large low-density tumor in the pancreatic neck/body that showed minimal accumulation.

**Figure 3.**
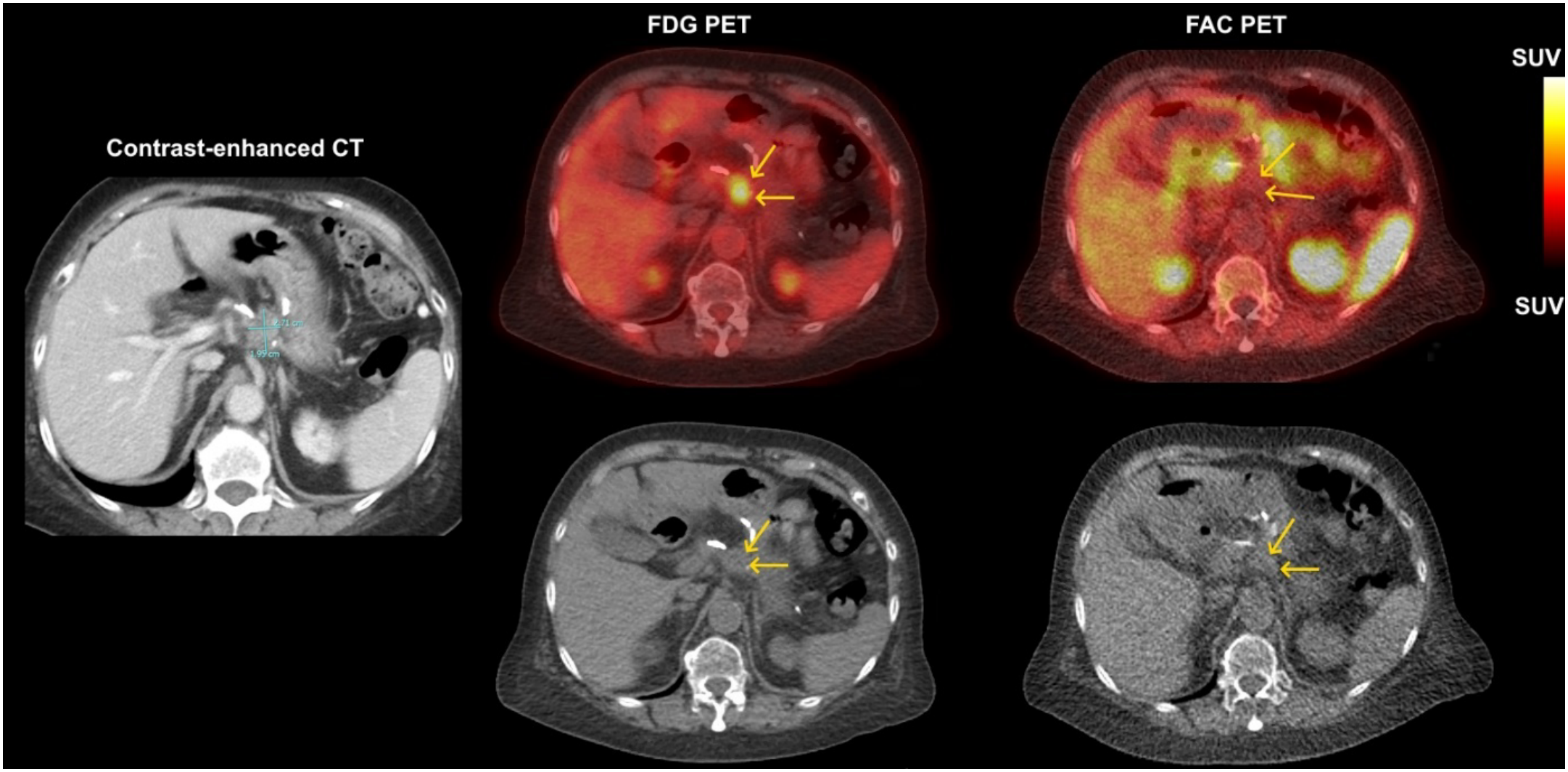
Coronal fused PET-CT images of a patient who underwent [^18^F]-FDG PET/CT, followed by [^18^F]-FAC PET/CT 9 days afterwards, both at ~60 min post injection. Contrast-enhanced CT was performed 4 months earlier, post distal pancreatectomy with unremarkable remaining pancreas; soft tissue encasing the proximal left gastric artery extending into the gastrohepatic ligament. Before the two PET studies, patient underwent a resection of pancreatic neuroendocrine tumor (10 years prior), a laparoscopic distal pancreatectomy (2 years prior) and chemotherapy (completed 10 months prior to PET imaging). Increased [^18^F]-FDG avid soft tissue was noted within the surgical bed, measuring 2.7 × 2.0 cm, with SUV_max_ of 6.1. No noticeable accumulation of [^18^F]-FAC was noted in the pancreas.

## DISCUSSION

The goal of this study was to use [^18^F]-FAC as a surrogate PET radiotracer to quantify gemcitabine tumor drug uptake and biodistribution in pancreatic cancer patients. The principal finding was that [^18^F]-FAC did not demonstrate measurable focal uptake in pancreatic cancer lesions. Dynamic imaging showed no evidence of specific tumor retention, and pharmacokinetic modeling was not reliable because of the absence of identifiable tumor accumulation. Plasma metabolite analysis demonstrated that the vast majority of [^18^F]-FAC underwent deamination within 5 min after intravenous injection. The presented results highlight a limitation in using nucleoside analogs for PET imaging in stroma-rich tumors.

Gemcitabine is a deoxycytidine analog whose biological activity depends on cellular transport and intracellular phosphorylation, primarily by deoxycytidine kinase, followed by incorporation of active metabolites into DNA and inhibition of DNA synthesis. However, gemcitabine disposition is also strongly influenced by cytidine deaminase-mediated inactivation. Thus, the balance between deoxycytidine kinase-dependent activation and cytidine deaminase-mediated degradation is a central determinant of gemcitabine exposure and efficacy.

Prior studies have shown that [^18^F]-FAC undergoes cytidine deaminase-mediated deamination, producing radiometabolites that are not substrates for deoxycytidine kinase and therefore do not report specifically on deoxycytidine kinase-dependent trapping. This limitation was a key motivation for developing second-generation, more metabolically stable probes such as [^18^F]-CFA, which are better suited for imaging deoxycytidine kinase activity because they are less susceptible to cytidine deaminase-mediated degradation. Our rationale for evaluating [^18^F]-FAC was based on a different biological question. Gemcitabine pharmacology is governed by competing metabolic processes: activation by deoxycytidine kinase and inactivation by cytidine deaminase. Because [^18^F]-FAC is susceptible to both pathways, it is conceptually attractive as a more complete gemcitabine-like metabolic surrogate than cytidine deaminase-resistant tracers, which primarily isolate the deoxycytidine kinase-dependent component. However, the present clinical data demonstrate that this concept is not feasible in practice.

Schwarzenberg et al. performed the first biodistribution studies of [^18^F]-FAC in humans, including in a patient with diffuse large B-cell lymphoma, which demonstrated an increased radiotracer uptake in an axillary lymph node conglomerate (*9*). Analogous to dCK-dependent prodrugs cytarabine, gemcitabine, and decitabine, [^18^F]-FAC undergoes deamination by cytidine deaminase (*10,11*). The resulting radiometabolites, which are not a substrate for dCK, confound the specificity of [^18^F]-FAC PET. Data in mice show that at 1 min after intravenous injection, ~14% of [^18^F]-FAC is deaminated (*10*). The percentage however rises to ~90% at 30 min. Humans express significantly more deaminase activity than mice (*12*), resulting in a faster rate of deamination as confirmed by our analysis. The radiotracer is thus inactivated before it can navigate the complex delivery barriers inherent in hypovascular PDAC lesions that exhibit dense, desmoplastic stroma and high interstitial fluid pressure. Gemcitabine, like [^18^F]-FAC, is subject to rapid cytidine deaminase-mediated inactivation, however the implications differ for therapy and PET imaging: whereas gemcitabine it is given as a pharmacological drug dose, [^18^F]-FAC is given in tracer amounts and must remain intact long enough to generate detectable signal. Although cytidine deaminase susceptibility makes [^18^F]-FAC conceptually attractive as a gemcitabine-like metabolic surrogate, the same property renders it unsuitable as a stand-alone PET tracer for imaging drug delivery in PDAC.

This study has several limitations. First, it was a small pilot study involving six patients, and radiometabolite analysis was performed in a subset of patients. However, the absence of focal tumor uptake was consistent across all imaged patients, and rapid metabolism was sufficiently pronounced to explain the imaging findings. Second, because tumor uptake was minimal, pharmacokinetic modeling parameters could not be reliably estimated. Third, this study did not include cytidine deaminase inhibition or direct comparison with [^18^F]-CFA or another metabolically stable deoxycytidine kinase-targeted tracer. Finally, due to the lack of measurable tumor signal, clinical outcomes after gemcitabine-based therapy were not used to validate tracer uptake.

## CONCLUSION

Rapid metabolization of ^18^F-FAC in vivo precludes its use as a PET imaging agent of drug delivery in pancreatic cancer.

## LIST OF ABBREVIATIONS

[^18^F]-FAC: 2’-deoxy-2’-[18F] fluoro-β-D-arabinofuranosylcytosine
[^18^F]-FDG: [^18^F]Fluorodeoxyglucose
CT: computed tomography
HPLC: high performance liquid chromatography
PDAC: pancreatic ductal adenocarcinoma
PEGPH20: PEGylated recombinant human hyaluronidase
PET: positron emission tomography
SUV: standardized uptake value

## STATEMENTS AND DECLARATIONS

### Ethics Approval and consent to participate

The protocol was approved by the Memorial Sloan Kettering Cancer Center’s Internal Review Board and by the Radioactive Drug Research Council. The study was performed in line with the principles of the Declaration of Helsinki. Written informed consent was obtained from all individual participants included in the study.

### Consent for publication

Written informed consent was obtained from the patient for publication of this study and accompanying images.

### Data availability

The datasets generated during and/or analyzed during the current study are available from the corresponding author on reasonable request.

## Acknowledgements

The authors declare that they have no acknowledgments to report.

## REFERENCES

1. Siegel RL, Kratzer TB, Giaquinto AN, Sung H, Jemal A. Cancer statistics, 2025. CA Cancer J Clin. 2025;75:10–45.

2. Yan W, Liu X, Wang Y, et al. Identifying Drug Targets in Pancreatic Ductal Adenocarcinoma Through Machine Learning, Analyzing Biomolecular Networks, and Structural Modeling. Front Pharmacol. 2020;11:534.

3. Doleh Y, Lal LS, Blauer-Petersen C, Antico G, Pishvaian M. Treatment patterns and outcomes in pancreatic cancer: Retrospective claims analysis. Cancer Med. 2020;9:3463–3476.

3. Kim W, Le TM, Wei L, et al. [18F]CFA as a clinically translatable probe for PET imaging of deoxycytidine kinase activity. Proc Natl Acad Sci U S A. 2016:113:4027–4032.

4. Gangangari KK, Humm JL, Larson SM, Pillarsetty NVK. TMSOTf assisted synthesis of 2’-deoxy-2’-[18F]fluoro-beta-D-arabinofuranosylcytosine ([18F]FAC). PLoS One. 2018;13:e0196784.

5. Russell J, Pillarsetty N, Kramer RM, et al. In Vitro and In Vivo Comparison of Gemcitabine and the Gemcitabine Analog 1-(2’-deoxy-2’-fluoroarabinofuranosyl) Cytosine (FAC) in Human Orthotopic and Genetically Modified Mouse Pancreatic Cancer Models. Mol Imaging Biol. 2017;19:885–892.

6. Russell J, Grkovski M, O’Donoghue IJ, et al. Predicting Gemcitabine Delivery by (18)F-FAC PET in Murine Models of Pancreatic Cancer. J Nucl Med. 2021;62:195–200.

7. Chintamaneni PK, Pindiprolu S, Swain SS, et al. Conquering chemoresistance in pancreatic cancer: Exploring novel drug therapies and delivery approaches amidst desmoplasia and hypoxia. Cancer Lett. 2024;588:216782.

8. Zeng S, Pöttler M, Lan B, Grützmann R, Pilarsky C, Yang H. Chemoresistance in Pancreatic Cancer. Int J Mol Sci. 2019;20.

9. Schwarzenberg J, Radu CG, Benz M, et al. Human biodistribution and radiation dosimetry of novel PET probes targeting the deoxyribonucleoside salvage pathway. Eur J Nucl Med Mol Imaging. 2011;38:711–721.

10. Shu CJ, Campbell DO, Lee JT, et al. Novel PET probes specific for deoxycytidine kinase. J Nucl Med. 2010;51:1092–1098.

11. Shipley LA, Brown TJ, Cornpropst JD, Hamilton M, Daniels WD, Culp HW. Metabolism and disposition of gemcitabine, and oncolytic deoxycytidine analog, in mice, rats, and dogs. Drug Metab Dispos. 1992;20:849–855.

12. Ho DH. Distribution of kinase and deaminase of 1-beta-D-arabinofuranosylcytosine in tissues of man and mouse. Cancer Res. 1973;33:2816–2820.

